# Midlife Insomnia, Suvorexant Treatment, Risk of Dementia and Mild Cognitive Impairment: Sex-Specific Associations with Time to ADRD Diagnosis

**DOI:** 10.64898/2026.12.07.26369776

**Authors:** Kenny Vetter, Yu Hou, Kakit Cheung, Katherine Ladner, Seongjoon Won, Katherine A. Murphy, Saeid Sadeghian, Brendan P. Lucey, Michael Howell, Rui Zhang, Bin Zhang, Dongming Cai

## Abstract

**Importance:** The relationship between midlife insomnia and Alzheimer disease and related dementias (ADRD) is bidirectional, yet sex-specific effects and the disease-modifying potential of pharmacologic treatments remain poorly understood.

**Objective:** To investigate the sex-specific association of midlife insomnia with ADRD and mild cognitive impairment (MCI) risk, and to evaluate associations between suvorexant use and these outcomes in adults with insomnia.

**Design, Setting, and Participants:** This retrospective, population-based study used two data sources. First, the All of Us database identified an incident midlife insomnia cohort of 18,730 adults (diagnosed between ages 45 and 60 years) and 1:2 propensity score–matched them to 37,864 controls without insomnia. Second, an active-comparator virtual clinical trial was conducted using the MarketScan commercial claims database (2013-2021). Adults aged 45 to 120 years with insomnia who were newly prescribed suvorexant (n=10,983 for ADRD analysis; n=11,143 for MCI analysis) were 1:1 propensity score–matched to comparators receiving non-DORA hypnotic medications.

**Exposures:** Diagnosis of midlife insomnia and therapeutic exposure to suvorexant compared with traditional non-DORA hypnotics.

**Main Outcomes and Measures:** Time to incident diagnosis of ADRD and MCI, assessed with Cox proportional hazards models and Kaplan-Meier survival curves.

**Results:** Patients with midlife insomnia (diagnosis at ages 45-60) had an increased risk and earlier onset of ADRD (males HR 2.60, 95% CI: 1.73-3.90; females HR 1.86, 95% CI: 1.25-2.78) and MCI (males HR 4.14, 95% CI: 3.30-5.18; females HR 3.69, 95% CI: 3.02-4.50) compared with those without insomnia. The earlier onset of ADRD associated with insomnia was observed primarily in women, whereas its effects on MCI were mostly seen in men. DORA exposure reduced the risk (1.88% versus 2.73%, P = .001) and delayed ADRD onset in insomnia patients aged 45-120, particularly in older women (61-120 years). DORA exposure also reduced the risk (1.66% versus 2.64%, P = .001) and delayed MCI onset in men and women aged 61-120.

**Conclusions and Relevance:** Suvorexant use was associated with fewer ADRD diagnoses overall and fewer MCI diagnoses among older adults compared with non-DORA hypnotics. These observational findings warrant prospective investigation and do not establish a preventive or disease-modifying effect of suvorexant.

**Key Points:** *Question:* What is the effect of midlife insomnia on dementia in men *versus* women, and does suvorexant modify that risk?

*Findings:* Midlife insomnia increased the risks of Alzheimer disease and related dementias (ADRD) and mild cognitive impairment (MCI), with an earlier ADRD onset in women and an earlier MCI onset in men. In a matched virtual trial, suvorexant was associated with a lower risk and a delayed onset of ADRD and MCI compared with non-DORA hypnotics.

*Meaning:* Midlife insomnia might be a sex-specific risk factor for cognitive decline, and inhibiting orexin signaling with suvorexant may mitigate this risk.

## Introduction

Alzheimer’s disease (AD) and related dementias (ADRD) are the seventh leading cause of death in the US.^1^ Two anti-amyloid therapies modestly slow disease progression in selected patients with early AD.^2,3^ Moreover, compelling evidence suggests that several modifiable risk factors are associated with ADRD.^4^ Insomnia is a modifiable risk factor associated with accelerated progression to AD.^5^ Insomnia symptoms, including difficulty initiating and maintaining sleep, predict the development of AD and may be among the earliest noticeable symptoms prior to cognitive decline.^6,7^ However, the relationship between insomnia and ADRD is complex and likely bidirectional.^6,7^ Higher sleep maintenance efficiency has been associated with better cognitive function.^8^ Evidence suggests that sleep dysfunction is associated with accelerated changes in AD pathology, including increased Aβ and tau levels observed in both humans and animal models.^9–11^ On the other hand, results from objective sleep measures, such as actigraphy or polysomnography, linking sleep variables to cognitive decline vary across large cohort studies.^12,13^

A lack of understanding the sex-specific impact on insomnia and its associations with ADRD may contribute to this heterogeneity. For instance, insomnia is more common among women and typically emerges or worsens during the menopause transition in midlife. The timing of a peri-menopausal period often coincides with the development of preclinical AD pathology, decades before cognitive symptoms develop.^14^ Therefore, we conducted a population-based cohort study to examine whether midlife insomnia differentially impacts the risks of developing ADRD and mild cognitive impairment (MCI) in men *versus* women, and whether pharmacological treatments of insomnia could influence the incidence and time to diagnosis of ADRD and MCI. We focused on suvorexant, a dual orexin receptor antagonist (DORA) that blocks orexin-A and orexin-B, wake-promoting neuropeptides, from binding to orexin receptor types 1 and 2 to promote sleep, and is associated with a lower risk of dependence or disruption of natural sleep staging than other sleep hypnotics.^15^

## Methods

### Study Design to Determine the Impact of Insomnia on ADRD/MCI Risks

We used the All of Us Research Program database^16^ to assess how midlife insomnia affects the risk of developing ADRD and MCI (Supplemental Figure 1a). Analyses were conducted using Curated Data Repository version 9 (CDRv9), which includes data from more than 747,000 participants and has a data cutoff date of January 1, 2025.

We identified individuals with a first diagnosis of insomnia between the ages of 45 and 60 to form the midlife insomnia cohort. Insomnia was defined by ICD-9/10 codes (eMethods 1), with the earliest diagnosis as the index date. Individuals with a documented diagnosis of insomnia before age 45 or after age 60 were excluded.

For comparison, we constructed a control cohort of individuals with no recorded diagnosis of insomnia in available electronic health records (EHR). To reduce potential confounding, we performed 1:2 nearest-neighbor propensity score matching (PSM) without replacement, matching each insomnia case to two non-insomnia controls. Propensity scores were estimated using a logistic regression model that included demographic variables (age at the index date, sex at birth, race, ethnicity, and index year) and clinical covariates assessed prior to the index date. These covariates included history of hypertension, diabetes, depression, anxiety, stroke, obstructive sleep apnea (OSA), REM sleep behavior disorder, and the Charlson Comorbidity Index (CCI).^17^ Matching required the same sex and index age and year within ±1 year; controls were indexed at their earliest recorded EHR condition within that window (Supplemental Table 1). Participants without at least one suitable control were excluded from the matched samples.

ADRD included Alzheimer disease, vascular dementia, Lewy body dementia, frontotemporal dementia, and primary progressive aphasia; MCI was defined separately (ICD codes in eMethods 1). Participants with a prior ADRD or MCI diagnosis dated before their index date were likewise excluded.

To quantify the association between midlife insomnia and risks of ADRD/MCI, Cox proportional hazards models were applied after adjusted for covariates including sex at birth, race, ethnicity, index age, and comorbid conditions. Hazard ratios (HRs) and 95% confidence intervals (CIs) were reported. The Kaplan-Meier (KM) survival analyses were performed to estimate time to ADRD or MCI diagnosis. Time-to-event was defined as the number of days from the index date to the earliest documented diagnosis of ADRD or MCI. Participants were censored at the date of their last recorded clinical visit. Groups were compared with log-rank tests, including sex-stratified analyses.

### Virtual clinical trial (VCT)

As summarized in Supplemental Figure 1b, we used the MarketScan EHR database^18,19^ to conduct a retrospective, active-comparator cohort study that mimicked the target clinical trial (virtual clinical trial; VCT) to assess the impact of DORA exposure on ADRD and MCI. We used de-identified enrollment, medical, and pharmacy claims from 2013 to 2021. We identified 908,593 adults aged 45 to 120 years with a coded diagnosis of insomnia (eMethods 2). The specificity of the diagnosis was further confirmed by linking prescription claims to insomnia use in the Medication Indication (MEDI) database.

Suvorexant users (5-20 mg) were identified by National Drug Codes (Supplemental Table 2). The active-comparator cohort included patients with insomnia who were newly treated with traditional, non-DORA hypnotic medications, specifically restricting inclusion to Z-drugs and benzodiazepines approved for insomnia (Supplemental Tables 3 and 4). Of note, more than 90% of individuals in the DORA cohort had been previously exposed to traditional hypnotic medications. Patients who began DORA without a preexisting diagnosis of insomnia were excluded and, in turn, off-label prescriptions for other psychiatric or sleep factors were removed. We also excluded those with less than 6 months (180 days) of continuous enrollment before the index date. In addition, individuals with a diagnosis of ADRD or MCI during the baseline period were excluded from the analysis.

For each DORA-exposed patient, we calculated the index offset days, defined as the number of days from the first insomnia diagnosis to the date of the first sleep medication dispensing. To avoid immortal-time bias and ensure comparable follow-up, the comparators were assigned an imputed pseudo-index date. This was done through a matching adjustment that offset the comparator’s first insomnia diagnosis date by the exact index-offset days observed in their 1:1-matched DORA-exposed partner. A minimum 6-month washout period prior to the index date was required to ensure participants were free of exclusionary neurodegenerative diagnoses to capture all incident outcomes. The main outcome was diagnosis of ADRD or MCI, i.e., the first incidence of an ICD-9 or 10 code for ADRD or MCI. The onset was defined as the number of days from the index (or pseudo-index) date to the first reported primary or secondary outcome. Patients who did not experience an outcome were censored at the end of their medical coverage.

### Propensity Score Matching

We applied high-dimensional propensity score matching to adjust for baseline characteristics and to minimize confounding by indication. The DORA-exposed participants were matched 1:1 with non-exposed active comparators by continuous age, sex, and amount of medical coverage, as well as a detailed baseline medical history of comorbid conditions. To build this baseline comorbidity profile, we extracted high-frequency (≥ 0.05%) non-neurological ICD codes from the medical claim history of the DORA-exposed cohort. We then mapped these ICD codes to disease phenotypes (PheCodes) using PheMap, a multi-resource knowledge base for high-throughput phenotyping in electronic health records.^20^ PheCodes were grouped into nine domains for matching (Supplemental Tables 5 and 6; eMethods 2). To ensure optimal covariate balance within specific sub-populations, propensity score matching was performed independently for the whole cohort (ages 45-120) and re-calculated separately for each age- and sex-stratified sub-analysis. A few differences between the total number of matched patients and the number of matched patients in the stratified analyses are noted, as the logistic regression weights were somewhat different in the sub-cohort analysis.

### Matching and Statistical Analysis

The number of study participants was based on the number of participants in the MarketScan database who met eligibility criteria. Because we used fixed retrospective data, we did not perform an a priori power calculation. We assessed outcome prevalence in the matched groups with Chi-square (χ²) analysis. The time-to-event data was presented using KM survival curves and statistical analysis using the log-rank test. The Cox proportional hazards regression models were applied to estimate HRs and 95% CIs for outcome risk. The incidence rate ratios (IRRs) were calculated using negative binomial regression models to evaluate onset delay and exposure-response associations (assessed via prescription fill frequency), incorporating person-time and overdispersion in the count data. Age was used as a continuous variable for matching and as a categorical variable (45-120 years, 45-60 years, 61-120 years) for stratified subgroup and sensitivity analyses. Treatment persistence and exposure intensity were assessed by the total number of prescriptions filled and the cumulative milligram dosage. MarketScan did not collect race/ethnicity data. Data management and statistical analyses were carried out using SAS software, version 9.4, with a 2-sided *P* < .05.

## Results

### Baseline Characteristics of the Study Cohorts from AllofUs Database

Among more than 747,000 participants in the AllofUs controlled-tier release (CDRv9; C2025Q4R6), 20,296 participants met the definition of midlife insomnia (first insomnia diagnosis between ages 45-60 yr). The final analytic cohort included 18,730 participants with midlife insomnia and 37,864 controls without any recorded insomnia diagnosis. Mean (± SD) age at index was 53.3 ± 4.4 years in the Insomnia cohort and 53.4 ± 4.6 years in the Control cohort (standardized mean difference [SMD] = 0.032). Women accounted for 65.9% of both cohorts (SMD ≈ 0). Racial and ethnic distributions were comparable. Comorbidities including diabetes and REM sleep behavior disorder showed SMDs below 0.10, indicating a sign of balance^21^, whereas comorbidities like hypertension and OSA were slightly higher in the Insomnia cohort than the Control cohort (Supplemental Table 1).

### The Impact of Insomnia on Risks of Developing ADRD and MCI

Cox models showed that insomnia was associated with higher hazards of ADRD (Figure 1a; males HR 2.60, 95% CI: 1.73-3.90, and females HR 1.86, 95% CI: 1.25-2.78) and MCI (Figure 2a; males HR 4.14, 95% CI: 3.30-5.18, and females HR 3.69, 95% CI: 3.02-4.50). Patients with insomnia showed an earlier onset of ADRD (Figure 1b; *P* < .001) and MCI (Figure 2b; *P* < .001) compared with those without insomnia (non-insomnia). These effects were primarily driven by females with insomnia in the development of ADRD (Figure 1c and 1d; *P* < .001) but mostly driven by males with insomnia in the development of MCI (Figure 2c and 2d; *P* < .001).

**Figure 1.**
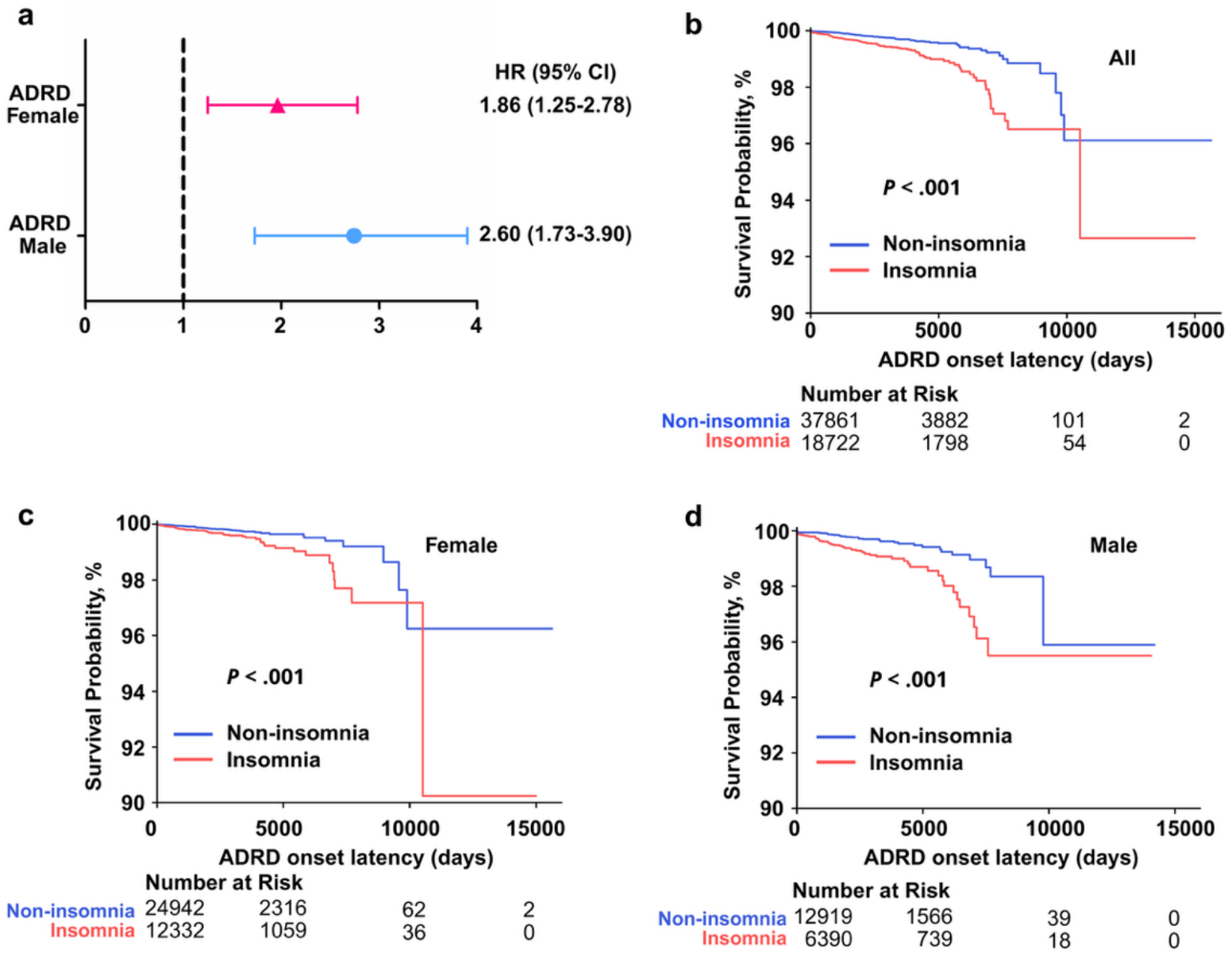
Insomnia Increases the Risks of Developing ADRD in Both Males and Females. **a**. Both males and females with insomnia showed a greater risk of developing ADRD, with HR (95% CI) 1.86 (1.25-2.78) in females and 2·60 (1.73-3.90) in males. **b**. The Kaplan-Meier (KM) survival analyses of the time-to-event indicated an earlier onset of ADRD in patients with insomnia compared to patients without insomnia (*P* < .001). For the Midlife Insomnia group (Pink), the index date was set as the date of the first insomnia diagnosis. For the control group (Blue), the index age was set within ±1 year and the index year within ±1 year of a corresponding matched insomnia case. The curves show a statistically significant difference in survival probability of patients with insomnia (*P* < .001), with a lower cumulative incidence of ADRD observed in patients without insomnia. **c**. This effect was driven primarily by female subjects with insomnia (p=0·0002), although **d**. male subjects with insomnia showed a smaller, yet still statistically significant difference when compared to non-insomnia counterparts (*P* < .001).

**Figure 2.**
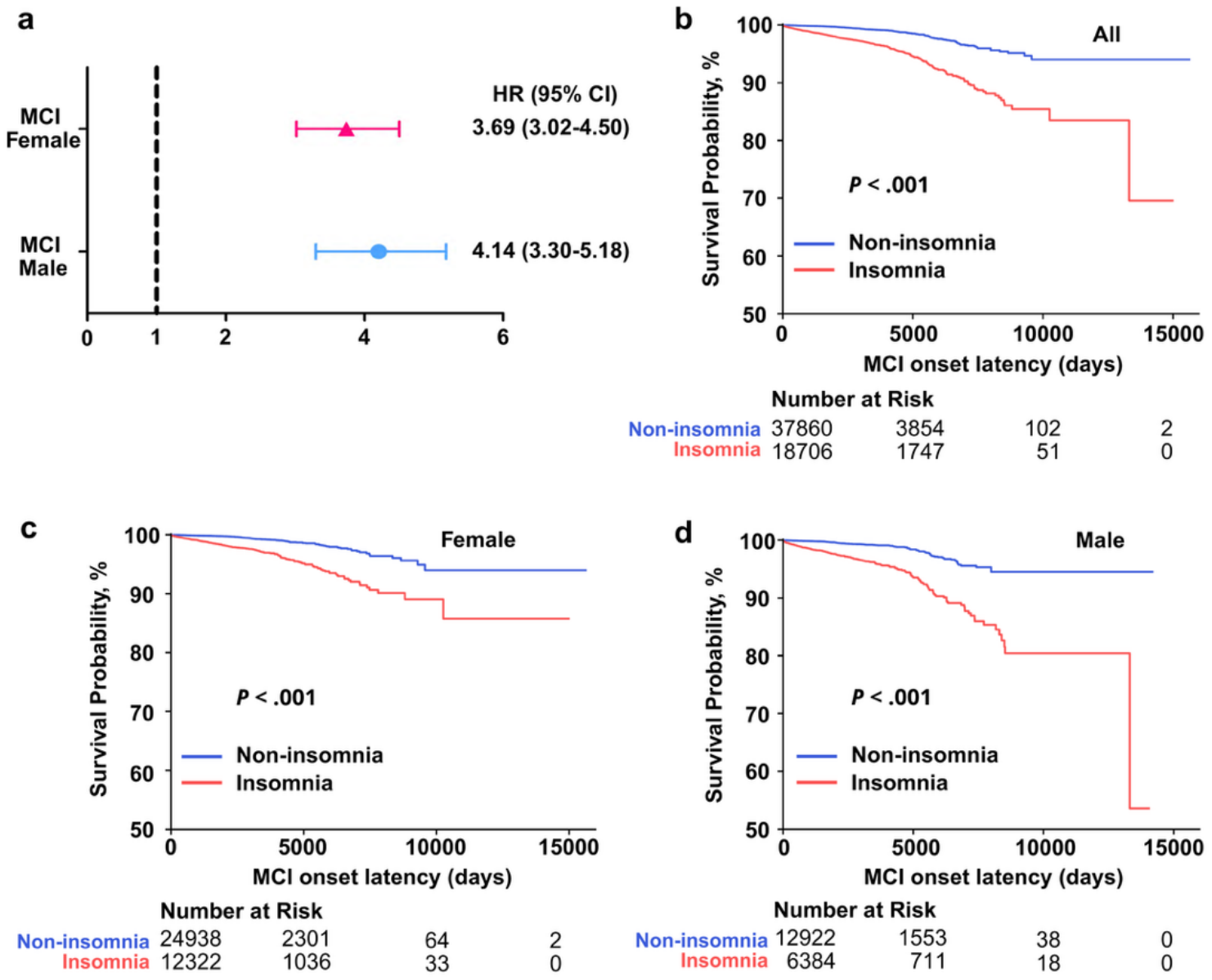
Insomnia Increases the Risks of Developing MCI in Both Males and Females. **a**. Both males and females with insomnia showed a greater risk of developing MCI, with HR (95% CI) of 3.69 (3.02-4.50) in females and 4.14 (3.30-5.18) in males. **b**. The Kaplan-Meier (KM) survival analyses of the time-to-event indicated an earlier onset of MCI in patients with insomnia compared to patients without insomnia (*P* < .001). For the Midlife Insomnia group (Pink), the index date was set as the date of the first insomnia diagnosis. For the control group (Blue), the index age was set within ±1 year and the index year within ±1 year of a corresponding matched insomnia case. The curves show a statistically significant difference in survival probability of insomnia patients (*P* < .001), with a lower cumulative incidence of MCI observed in patients without insomnia. c. and d. This effect was driven primarily by male subjects with insomnia (*P* < .001), although female subjects with insomnia showed a smaller, yet still statistically significant difference when compared to non-insomnia counterparts (*P* < .001).

### The Impact of DORA Treatment on ADRD Development

Adults aged 45-120 with an insomnia diagnosis and DORA exposure (n=10,983) were 1:1 propensity score matched to an equal number of adults diagnosed with insomnia who had exposure to a non-DORA sleep medication (Supplemental Tables 2-4), using age, sex, and comorbidities as covariates (Figure 3a and Supplemental Table 5). Among participants aged 45-120, time-to-event KM analysis showed a statistically significant separation in disease-free survival between the DORA-exposed female group and the non-exposed female group, favoring the DORA-exposed group (Figure 3b; p = ·0017). There was a trend but no statistically significant separation between the disease-free survival of the DORA-exposed male group and the non-exposed male group (*P* = .09). Overall, ADRD was less common among DORA users (Figure 3c; 1.88% versus 2.73%, *P* < .001). When we compared the median time from insomnia diagnosis to ADRD diagnosis between DORA-exposed subjects (n = 207) and non-exposed subjects (n = 300), we observed a significant delay of 434.5 days (∼14.5 months) in the onset of ADRD (Supplemental Figure 2a, *P* < .001). Higher cumulative dose (> 650 mg) and ≥3 prescriptions were associated with lower ADRD incidence (Figure 3d; *P* < .001). Furthermore, Chi-square (χ²) analysis of incidence rates suggests that DORA exposure reduced the Relative Risk (RR) of ADRD development by 23-31% when comparing the probability of outcomes in the DORA-exposed group versus the non-DORA control group (23% reduction, *P* = .008 for age 45-60 group, and 31% reduction, *P* = .002 for age 61-120 group; Table 1). There was no significant difference in the RR between the male DORA-exposed group and the female DORA-exposed group. However, in sex-specific insomnia subgroups, only females aged 61-120 in the DORA-exposed group showed a statistically significant reduction in the RR of developing ADRD when compared to non-DORA control females (40% reduction, *P* = .002; Table 1).

**Figure 3.**
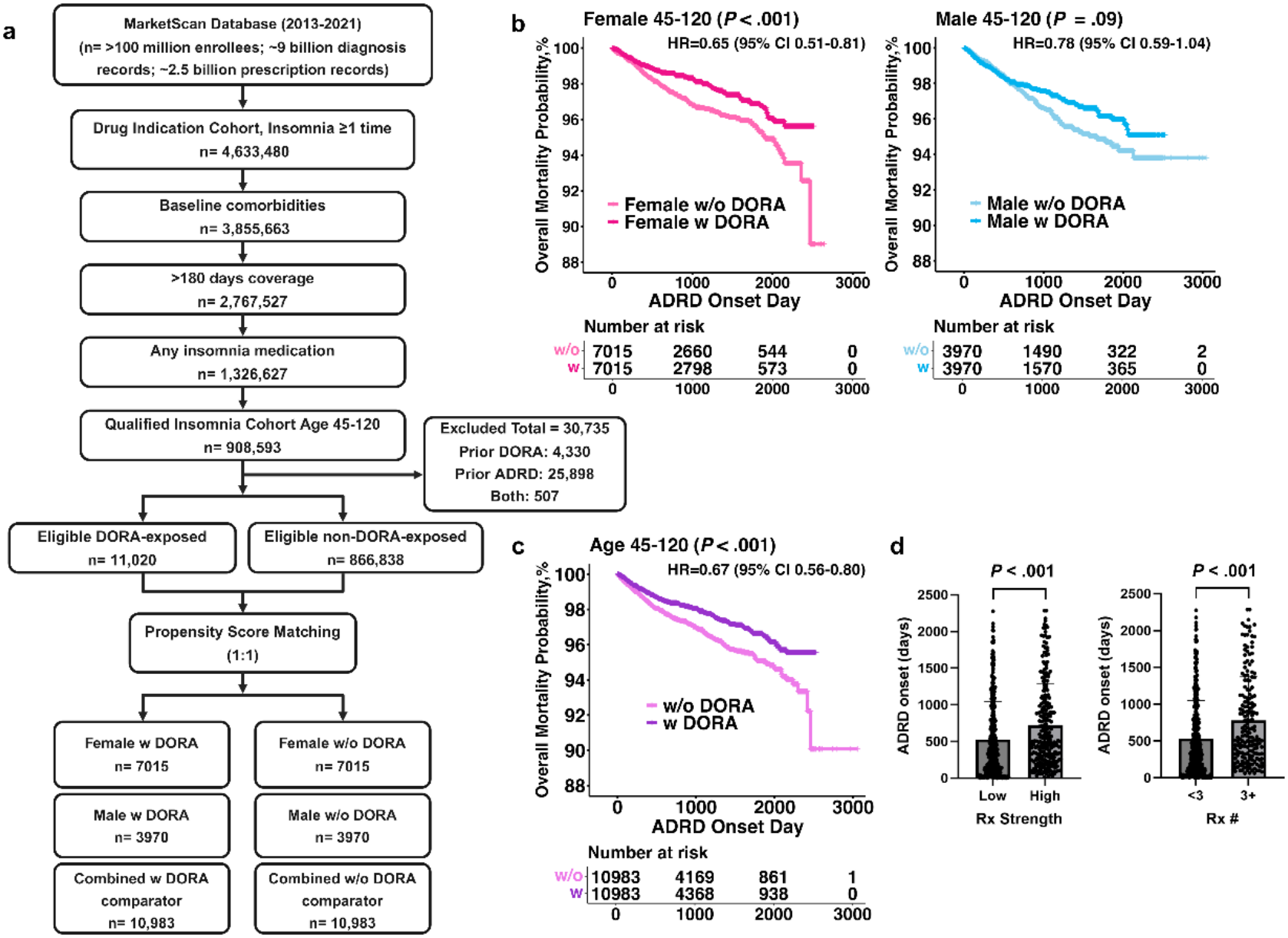
DORA treatment delays the onset of ADRD in a dose-dependent manner. **a.** Detailed flowchart shows the selection process for virtual clinical trial participants. **b.** Kaplan-Meier curves show the impact of DORA treatment on ADRD risk for participants aged 45-120. **b.** DORA treatment reduces ADRD risk significantly in females but not in males. Male DORA-exposed group (Deep Blue line); the propensity score-matched non-DORA comparator group (Light Blue line); female DORA-exposed group (Deep Pink line); the propensity score-matched non-DORA comparator female group (Light Pink line). **c.** DORA treatment reduces overall ADRD risk combined females and males. DORA-exposed group (Deep purple line); the propensity score-matched non-DORA comparator group (Light purple line). **d.** ADRD risk is reduced in a dose-dependent manner: participants who received a “high” (> 650 mg) cumulative dose and those with 3^+^ DORA prescriptions had less risk of ADRD development.

**Table 1.** Incidence rates and risk estimates for ADRD and MCI, stratified by age group and sex. Relative risk (RR) and risk reduction percentage compare the probability of the outcome in the DORA-exposed group, particularly suvorexant, with that in the non-DORA group. Key statistics include Chi-square (χ²) results, p-values, and the HR for the treatment effect, along with interaction analyses to assess sex-based effect modification. Green rows: combined male and female insomnia subjects; Blue rows: males only; Pink rows: females only.

| **Sex** | **Age Group** | **Participants per Group N** | **ADRD Incidence non-DORA N (%)** | **ADRD Incidence DORA N (%)** | **RR** | **Risk Reduction (%)** | **Key statistics of DORA Exposure effect** | **Key statistics of Sex effect** |
|---|---|---|---|---|---|---|---|---|
| Both | 45-60 | 8,171 vs 8,171 | 110 (1·35%) | 76 (0·93%) | 0·69 | 0·31 | χ<sup>2</sup>=7·1133; P=0·0077; HR≈0·672 | χ<sup>2</sup>=1·7968; P=0·1801; HR≈0·732 |
| Both | 61-120 | 2,813 vs 2,813 | 186 (6·61%) | 134 (4·76%) | 0·72 | 0·28 | χ<sup>2</sup>=10·1084; P=0·0015; HR≈0·697 | χ<sup>2</sup>=0·0776; P=0·7806; HR≈0·952 |
| Male | 45-60 | 2,825 vs 2,825 | 37 (1·31%) | 32 (1·13%) | 0·86 | 0·14 | χ<sup>2</sup>=0·5107; P=0·4748; HR≈0·842 | N/A |
| Male | 61-120 | 1,147 vs 1,147 | 72 (6·28%) | 57 (4·97%) | 0·79 | 0·21 | χ<sup>2</sup>=2·2481; P=0·1338; HR≈0·767 | N/A |
| Female | 45-60 | 5,346 vs 5,346 | 59 (1·10%) | 44 (0·82%) | 0·75 | 0·25 | χ<sup>2</sup>=2·5738; P=0·1056; HR≈0·726 | N/A |
| Female | 61-120 | 1,665 vs 1,665 | 114 (6·85%) | 76 (4·56%) | 0·67 | 0·33 | χ<sup>2</sup>=9·3971; P=0·0022; HR≈0·635 | N/A |
| **Sex** | **Age Group** | **Participants per Group N** | **MCI Incidence non-DORA N (%)** | **MCI Incidence DORA N (%)** | **RR** | **Risk Reduction (%)** | **Key statistics of DORA Exposure effect** | **Key statistics of Sex effect** |
| Both | 45-60 | 8,192 vs 8,192 | 75 (0·92%) | 70 (0·85%) | 0·92 | 0·08 | χ<sup>2</sup>=0·3379; P=0·05611; HR≈0·908 | χ<sup>2</sup>=0·0041; P=0·9488; HR≈1·016 |
| Both | 61-120 | 2,952 vs 2,952 | 78 (2·64%) | 49 (1·66%) | 0·63 | 0·37 | χ<sup>2</sup>=7·6391; P=0·0057; HR≈0·604 | χ<sup>2</sup>=0·3537; P=0·5520; HR≈0·843 |
| Male | 45-60 | 2,831 vs 2,831 | 20 (0·71%) | 24 (0·85%) | 1·2 | -0·2 | χ<sup>2</sup>=0·2599; P=0·6102; HR≈1·167 | N/A |
| Male | 61-120 | 1,197 vs 1,197 | 45 (3·76%) | 22 (1·84%) | 0·49 | 0·51 | χ<sup>2</sup>=8·2605; P=0·0041; HR≈0·473 | N/A |
| Female | 45-60 | 5,361 vs 5,361 | 44 (0·82%) | 46 (0·86%) | 1·05 | -0·05 | χ<sup>2</sup>=0·0081; P=0·9281; HR≈1·019 | N/A |
| Female | 61-120 | 1,755 vs 1,755 | 46 (2·62%) | 27 (1·54%) | 0·59 | 0·41 | χ<sup>2</sup>=5·6570; P=0·0174; HR≈0·562 | N/A |

### The Impact of DORA Treatment on MCI Development

For MCI, 11,143 DORA users were matched 1:1 with non-DORA users (Figure 4a; Supplemental Table 6). DORA treatment was associated with a trend toward delayed MCI onset in both male (*P* = .06) and female (*P* = .30) 45-120 age groups (Figure 4b). There was a trend toward lower MCI prevalence in DORA-exposed subjects compared with those with traditional non-DORA hypnotics (Table 1; 1.07% versus 1.22%, *P* = .28). Higher cumulative dose (> 650 mg) and ≥3 prescriptions were associated with lower observed MCI incidence (Figure 4c; *P* < .001). Similarly, we observed a trend toward delayed MCI onset in DORA-exposed subjects (n=119) compared with non-exposed subjects aged 45-120 (n=139) (Supplemental Figure 3a, *P* = .13).

**Figure 4.**
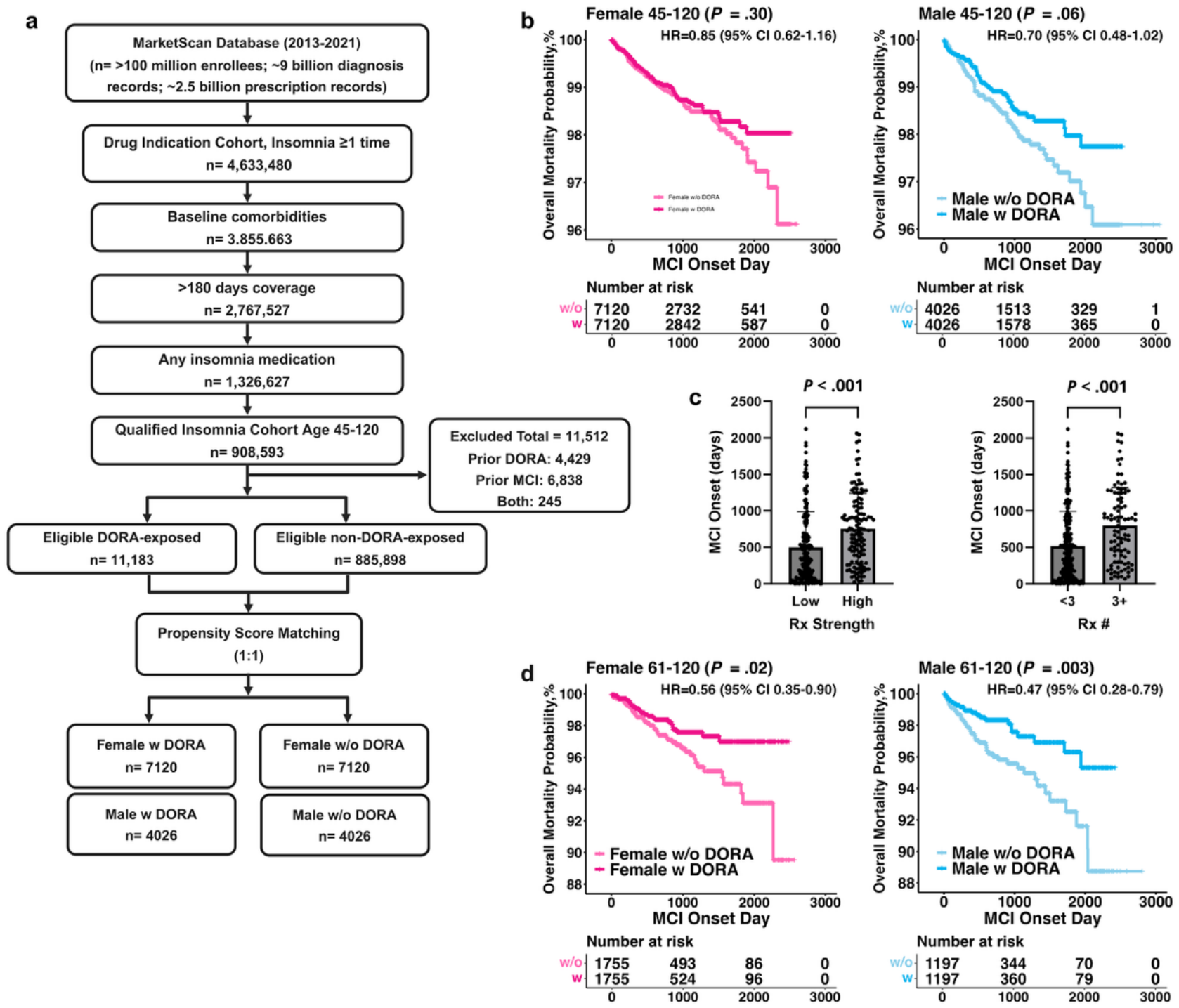
DORA treatment delays MCI onset in a dose-dependent manner. **a.** Detailed flowchart shows the selection process for virtual clinical trial participants. **b.** Kaplan-Meier curves show the impact of DORA treatment on MCI risk for participants aged 45-120. DORA treatment does not significantly reduce MCI risk in males (Deep and Light Blue lines) or females (Deep and Light Pink lines). **c.** MCI risk is reduced in a dose-dependent manner: participants who received a “high” (> 650 mg) cumulative dose and those with more than 3 DORA prescriptions had less risk of MCI development. **d.** Kaplan-Meier curves show that DORA treatment significantly delays MCI onset in both females (Deep and Light Pink lines) and males (Deep and Light Blue lines) aged 61-120 with insomnia.

Interestingly, time-to-event KM analysis in older patients aged 61-120 showed a statistically significant separation in disease-free survival to MCI between the DORA-exposed and non-exposed groups, favoring DORA exposure in both females (Figure 4d; *P* = .02) and males (*P* = .003). When female and male subjects aged 61-120 were combined, MCI was significantly less common in patients with DORA exposure than in those exposed to traditional non-DORA hypnotics (Figure 4f; 1·66% *versus* 2·64%, *P* < .009). The Chi-square (χ²) analysis of incidence rates suggests that DORA exposure reduced the RR of MCI development in the 61-120 age group (37% reduction, *P* = .006; Table 2), but not in the 45-60 age group (*P* = .06). Moreover, when examining sex-specific insomnia subgroups, both female and male DORA-exposed groups showed a statistically significant reduction in the risk of MCI development compared with non-DORA controls (51% reduction, *P* = .004 for males, and 41% reduction, *P* = .002 for females; Table 1). Again, A trend toward delayed MCI onset in DORA-exposed subjects (n=49) compared with non-exposed subjects (n=78) aged 61-120 was seen but did not reach statistical significance possibly due to the smaller sample size (Supplemental Figure 3d, *P* = .2).

## Discussion

In this study, our findings indicate that insomnia increases the risk of developing ADRD (Figure 1) and MCI (Figure 2). Insomnia-driven earlier onset of ADRD development was greater in females (Figure 1), whereas insomnia-driven earlier onset of MCI development was earlier in males (Figure 2). Sex-specific differences in ADRD development have been shown, with higher ADRD risks in women than men.^22^ We hypothesize that a more noticeable insomnia-driven ADRD development in women may be attributable to menopause.^23^ The timing of a peri-menopausal period often coincides with the development of preclinical AD pathology, decades before cognitive symptoms develop.^14^ While menopause-related insomnia is well documented in the literature, its long-term effect on ADRD remains unclear. Future studies are needed to investigate the mechanisms underlying sleep disruption-induced neurodegenerative processes, such as elevated cytokines TNFα, IL-6, and CRP.^24^ Interestingly, the impact on the onset of MCI is greater in men than women. Given the heterogeneous etiologies of MCI, we speculate that subjects with insomnia-induced neurodegenerative processes may eventually develop into ADRD. Therefore, data regarding sex differences in insomnia-associated MCI development should be interpreted with caution.

Treatments for insomnia include pharmacological and non-pharmacological interventions.^25^ Prior evidence suggests that orexin signaling is closely related to ADRD. CSF orexin levels were higher in patients with moderate to severe AD, and knocking down orexin expression in a mouse model reduced total tau and p-Tau levels.^26,27^ Moreover, DORA drugs like suvorexant improve sleep and possibly enhance glymphatic clearance. The glymphatic system, the brain’s glia-mediated metabolite clearance system, is most active during non-rapid eye movement (NREM) sleep.^28^ Treatment with DORAs was shown to reduce CSF p-Tau and Aβ levels in cognitively normal adults^29^ and decrease tau-mediated neurodegeneration in P301S/APOE4 transgenic mice.^30^ DORAs could modulate AD risks by accelerating glymphatic clearance during sleep and reducing tau phosphorylation. However, large-scale human clinical trials investigating the association between DORA use and the incidence of ADRD/MCI are lacking.

In this study, we conducted a claims-based virtual clinical trial to determine whether the DORA agent suvorexant could modify ADRD and MCI risks in men and women with insomnia. Although our study is not a randomized controlled trial, target trial emulation using population-based data has yield important insights. For example, in adults with type 2 diabetes, starting a glucagon-like peptide-1 receptor agonists (GLP-1RA) or a sodium-glucose cotransporter-2 inhibitors (SGLT2i) was associated with a lower risk of ADRD compared to starting another second-line glucose-lower drug.^31^ DORA exposure significantly reduced risks and delayed the onset of ADRD development in patients with insomnia aged 45-120, with women showing more favorable responses, particularly in those aged 61-120 (Figure 3). One potential explanation for this difference in treatment response is that females have higher suvorexant exposure than males [Belsomra Package Insert]. Similarly, DORA exposure reduced risk and delayed MCI onset in both men and women, but only in the age group 61-120 (Figure 4). We speculate that, with heterogeneity in MCI diagnosis, patients in the age group of 61-120 may be more likely to have an underlying neurodegenerative process that the impact of DORA exposure potentially targets.

## Data Availability

The authors cannot share individual participant-level AllofUs data directly or remove it from the secure AllofUs Researcher Workbench environment. Qualified researchers may apply for authorized access to the AllofUs Controlled Tier data through the Researcher Workbench, subject to the program data-access requirements and Data User Code of Conduct. Similarly, individual participant-level data from the proprietary IBM MarketScan databases are stored securely in SAS format on the Minerva supercomputer at the Icahn School of Medicine at Mount Sinai. Due to commercial licensing agreements, the authors cannot publicly share the raw participant-level claims data or the proprietary data dictionary. Researchers who wish to access the raw dataset must independently establish a licensing agreement with Merative (formerly IBM Watson Health). We will provide the aggregated analytical results and share the study protocol, statistical analysis plans, and specific diagnostic/phenotype (PheCode) mapping codes. These materials will be made available upon publication and will remain available for 10 years thereafter upon request.

## Conclusions

Our study is the first to demonstrate sex-specific effects on midlife insomnia, dementia risks, and treatment responsiveness. There are several key findings. First, we report sex-specific effects of midlife insomnia on the risks of developing ADRD and MCI. The association among midlife insomnia, menopause, and ADRD warrants further investigation. Second, we identified sex-specific treatment responsiveness to DORA in delaying ADRD. Future studies are needed to fully characterize the mechanisms underlying DORA-induced protective effects against ADRD, such as differential modulation of glymphatic clearance in women *versus* men. Third, we identified a window of vulnerability when midlife insomnia is a modifiable risk factor, and ADRD/MCI can be prevented. DORA treatment appears more effective in those aged 61 and older, suggesting that DORA’s disease-modifying effects may take longer to manifest. Alternatively, a more potent orexin antagonist than suvorexant may be needed to achieve robust clinical benefits.

## Author Contribution

Equal Contributions: KV, YH, and KC contributed equally as co-first authors. RZ, BZ, and DC contributed equally as co-senior authors. Concept and Design: KV, YH, KC, KL, SW, KAM, SS, BL, MH, RZ, BZ, and DC. Acquisition, Analysis, or Interpretation of Data: KV, YH, KC, KL, SW, KAM, SS, BL, MH, RZ, BZ, and DC. Statistical Analysis: KK, BZ. Drafting of the Manuscript: KV, YH, KC, SS, and DC. Critical Review of the Manuscript for Important Intellectual Content: DC, MH, BL, SS. Obtained Funding: BZ, DC, RZ, KV, MH, and SS. Administrative, Technical, or Material Support: KC and BZ. Supervision: KV, KC, and DC. Data Access and Verification: YH, KC, RZ, and BZ directly accessed and verified the underlying data within their respective authorized data environments.

## Declaration of interests

None.

## Funding/Support

This study was supported by grants R01AG074010 and R01AG068030 (BZ and DC), U01AG046170 (BZ), and R01AG078154 (RZ) from the National Institutes of Health (NIH). KV received support from NIH NCATS grant T32TR004385. DC also received support from the University of Minnesota Dean’s Commitment Fund. MH and SS received support from a National Institutes of Health (NIH) grant (4RF1AG075101-03).

## Role of the Funder/Sponsor

The funding sources had no role in the design and/or conduct; collection and management; analysis and/or interpretation; preparation, review, or approval of the manuscript; or the decision to submit the manuscript for publication.

## Data Access, Responsibility, and Analysis

The data used in this study were obtained from the AllofUs controlled-tier release database (CDRv9; C2025Q4R6) and the proprietary IBM MarketScan Commercial Claims and Encounters and Medicare Supplemental databases. The authors cannot share individual participant-level AllofUs data directly or remove it from the secure AllofUs Researcher Workbench environment. Qualified researchers may apply for authorized access to the AllofUs Controlled Tier data through the Researcher Workbench, subject to the program’s data-access requirements and Data User Code of Conduct. Similarly, individual participant-level data from the proprietary IBM MarketScan databases are stored securely in SAS format on the Minerva supercomputer at the Icahn School of Medicine at Mount Sinai. Due to commercial licensing agreements, the authors cannot publicly share the raw participant-level claims data or the proprietary data dictionary. Researchers who wish to access the raw dataset must independently establish a licensing agreement with Merative (formerly IBM Watson Health). We will provide the aggregated analytical results and share the study protocol, statistical analysis plans, and specific diagnostic/phenotype (PheCode) mapping codes. These materials will be made available upon publication and will remain available for 10 years thereafter upon request.

## Notes

### Competing Interest Statement

The authors have declared no competing interest.

### Author Declarations

The data used in this study were obtained from the AllofUs controlled-tier release database (CDRv9; C2025Q4R6) and the proprietary IBM MarketScan Commercial Claims and Encounters and Medicare Supplemental databases.

