## Supplemental material for "Midlife Insomnia, Suvorexant Treatment, Risk of Dementia and Mild Cognitive Impairment: Sex-Specific Associations with Time to ADRD Diagnosis"

[1]N. Bud Grossman Center for Memory Research and Care, The University of Minnesota, Minneapolis, MN, 55455, USA [2]Department of Neurology, The University of Minnesota, Minneapolis, MN, 55455, USA[3]Geriatric Research Education & Clinical Center (GRECC), The Minneapolis VA Health Care System, Minneapolis, MN 55417, USA [4]Division of Computational Health Sciences, Department of Surgery, University of Minnesota, Minneapolis, MN, USA [5]Department of Genetics and Genomic Sciences, Icahn School of Medicine at Mount Sinai, New York, NY 10029, USA [6]Mount Sinai Center for Transformative Disease Modeling, Icahn School of Medicine at Mount Sinai, New York, NY 10029, USA [7]Icahn Institute for Data Science and Genomic Technology, Icahn School of Medicine at Mount Sinai, New York, NY 10029, USA [8]Division of Sleep Medicine, Department of Neurology, The University of Minnesota, Minneapolis, MN, 55455, USA

[#]co-first authors equal contributions.

***Corresponding authors**

Dongming Cai, MD, PhD

Professor and Director of N Bud Grossman Center for Memory Research and Care

Department of Neurology, University of Minnesota Medical School

Minneapolis, Minnesota

Email: cai00268@umn.edu

Telephone: 612-626-0652

Bin Zhang, PhD

Department of Genetics & Genomic Sciences

Department of Pharmacological Sciences

Department of Artificial Intelligence and Human Health

Mount Sinai Center for Transformative Disease Modeling

Icahn Genomics Institute

Icahn School of Medicine at Mount Sinai

1425 Madison Avenue, New York, NY 10029

Email: bin.zhang@mssm.edu

Telephone: 212-659-1726

Rui Zhang, PhD

Professor and Founding Chief

Division of Computational Health Sciences

Associate Director of Health Data Science and AI

Center for Learning Health System Sciences

University of Minnesota

Minneapolis, Minnesota

Email: ruizhang@umn.edu

Telephone: 612-626-1999

### Table of Contents

#### eTables

eTable 1. Baseline Demographics and Clinical Characteristics of the Propensity Score-Matched “Midlife Insomnia Cohort *versus* “Control Cohort”……Page 4

eTable 2. National Drug Codes for the DORA family……Page 5-6

eTable 3. Partial list of National Drug Codes for Benzodiazepines……Page 7-8

eTable 4. Partial list of National Drug Codes for Z-Drugs……Page 9-10

eTable 5. Baseline Demographics and Clinical Characteristics of the Propensity Score-Matched “Cohort without DORA” *versus* “Cohort with DORA” for VCT to Determine the Impact of DORA on ADRD……Page 11-12

eTable 6. Baseline Demographics and Clinical Characteristics of the Propensity Score-Matched “Cohort without DORA” *versus* “Cohort with DORA” for VCT to Determine the Impact of DORA on MCI……Page 13-14

eFigure 1. Cohort Selection Flow Diagram……Page 15-16

**Supplemental Table 1. Demographics and baseline clinical characteristics by different groups.**

| **Characteristic** | **Insomnia<br>(n= 18,730)** | **Control<br>(n= 37,864)** | **SMD** |
| --- | --- | --- | --- |
| **Age (mean ± SD)** | 53.3 ± 4.4 | 53.4 ± 4.6 | 0.032* |
| **Sex** | | | |
| Female | 12,334 (65.9%) | 24,942 (65.9%) | 0* |
| Male | 6,396 (34.1%) | 12,922 (34.1%) | 0* |
| **Race** | | | |
| White | 10,752 (57.4%) | 21,924 (57.9%) | 0.01* |
| Black or African American | 3,637 (19.4%) | 6,680 (17.6%) | 0.046* |
| Asian | 276 (1.5%) | 556 (1.5%) | 0* |
| American Indian or Alaska Native | 258 (1.4%) | 682 (1.8%) | 0.034* |
| Middle Eastern or North African | 72 (0.4%) | 187 (0.5%) | 0.017* |
| Native Hawaiian or Other Pacific Islander | 20 (0.1%) | 33 (0.1%) | 0.006* |
| More than one population | 897 (4.8%) | 2,217 (5.9%) | 0.047* |
| Others | 2,818 (15.0%) | 5,585 (14.8%) | 0.008* |
| **Ethnicity** | | | |
| Hispanic or Latino | 2,730 (14.6%) | 6,128 (16.2%) | 0.045* |
| Not Hispanic or Latino | 15,465 (82.6%) | 30,569 (80.7%) | 0.047* |
| Others | 535 (2.9%) | 1,167 (3.1%) | 0.013* |
| **Comorbidities** | | | |
| Hypertension | 6,903 (36.9%) | 8,540 (22.6%) | 0.313 |
| Diabetes | 225 (1.2%) | 246 (0.6%) | 0.058* |
| Obstructive Sleep Apnea | 2,242 (12.0%) | 2,597 (6.9%) | 0.175 |
| REM Sleep Disorder | 164 (0.9%) | 152 (0.4%) | 0.06* |

* An SMD less than 0.1 can be considered a sign of balance[5].

A standardized mean difference (SMD) $< |0.1|$ indicates balance. The insomnia cohort had a slightly higher percentage of participants with comorbidities, including hypertension and OSA, which could be contributory factors to insomnia.

**Supplemental Table 2. List of National Drug Code (NDC)**

| National Drug Code | Generic Name | Strength | Package Size | Therapeutic Class | Manufacturer |
| --- | --- | --- | --- | --- | --- |
| 00006000510 | Suvorexant | 5 MG | 10 | Anxiolytic/Sedative/Hypnot NEC | MERCK SHARP & DOHME CORP. |
| 00006000513 | Suvorexant | 5 MG | 3 | Anxiolytic/Sedative/Hypnot NEC | MERCK SHARP & DOHME CORP. |
| 00006000530 | Suvorexant | 5 MG | 30 | Anxiolytic/Sedative/Hypnot NEC | MERCK SHARP & DOHME CORP. |
| 00006003310 | Suvorexant | 10 MG | 10 | Anxiolytic/Sedative/Hypnot NEC | MERCK SHARP & DOHME CORP. |
| 00006003313 | Suvorexant | 10 MG | 3 | Anxiolytic/Sedative/Hypnot NEC | MERCK SHARP & DOHME CORP. |
| 00006003330 | Suvorexant | 10 MG | 30 | Anxiolytic/Sedative/Hypnot NEC | MERCK SHARP & DOHME CORP. |
| 00006032510 | Suvorexant | 15 MG | 10 | Anxiolytic/Sedative/Hypnot NEC | MERCK SHARP & DOHME CORP. |
| 00006032513 | Suvorexant | 15 MG | 3 | Anxiolytic/Sedative/Hypnot NEC | MERCK SHARP & DOHME CORP. |
| 00006032530 | Suvorexant | 15 MG | 30 | Anxiolytic/Sedative/Hypnot | MERCK SHARP & |

| | | | | | |
|---|---|---|---|---|---|
| | | | | NEC | DOHME CORP. |
| 00006033510 | Suvorexant | 20 MG | 10 | Anxiolytic/Sedative/Hypnot NEC | MERCK SHARP & DOHME CORP. |
| 00006033513 | Suvorexant | 20 MG | 3 | Anxiolytic/Sedative/Hypnot NEC | MERCK SHARP & DOHME CORP. |
| 00006033530 | Suvorexant | 20 MG | 30 | Anxiolytic/Sedative/Hypnot NEC | MERCK SHARP & DOHME CORP. |

This table includes the different packaging and dosages of DORA Suvorexant.

**Supplemental Table 3. Partial List of 7,934 National Drug Codes (NDCs)**

| National Drug Code | Generic Name | Strength | Package Size | Therapeutic Class | Manufacturer |
| --- | --- | --- | --- | --- | --- |
| 00003013350 | Clorazepate Dipotassium | 3.75 MG | 100 | ASH, Benzodiazepines | SQUIBB-MARK |
| 00003013360 | Clorazepate Dipotassium | 3.75 MG | 500 | ASH, Benzodiazepines | SQUIBB-MARK |
| 00003015750 | Clorazepate Dipotassium | 7.5 MG | 100 | ASH, Benzodiazepines | SQUIBB-MARK |
| 00003015760 | Clorazepate Dipotassium | 7.5 MG | 500 | ASH, Benzodiazepines | SQUIBB-MARK |
| 00003015950 | Oxazepam | 30 MG | 100 | ASH, Benzodiazepines | SQUIBB-MARK |
| 00003018550 | Diazepam | 2 MG | 100 | ASH, Benzodiazepines | SQUIBB-MARK |
| 00003018560 | Diazepam | 2 MG | 500 | ASH, Benzodiazepines | SQUIBB-MARK |
| 00003018575 | Diazepam | 2 MG | 1000 | ASH, Benzodiazepines | SQUIBB-MARK |
| 00003023850 | Diazepam | 5 MG | 100 | ASH, Benzodiazepines | SQUIBB-MARK |
| 00003023860 | Diazepam | 5 MG | 500 | ASH, Benzodiazepines | SQUIBB-MARK |
| 00003023875 | Diazepam | 5 MG | 1000 | ASH, Benzodiazepines | SQUIBB-MARK |
| 00003024550 | Diazepam | 10 MG | 100 | ASH, Benzodiazepin | SQUIBB-MARK |

| | | | | | |
|---|---|---|---|---|---|
| | | | | es | |
| 00003024560 | Diazepam | 10 MG | 500 | ASH, Benzodiazepines | SQUIBB-MARK |
| 00003024575 | Diazepam | 10 MG | 1000 | ASH, Benzodiazepines | SQUIBB-MARK |
| 00003029850 | Lorazepam | 0.5 MG | 100 | ASH, Benzodiazepines | SQUIBB-MARK |
| 00003029860 | Lorazepam | 0.5 MG | 500 | ASH, Benzodiazepines | SQUIBB-MARK |
| 00003029875 | Lorazepam | 0.5 MG | 1000 | ASH, Benzodiazepines | SQUIBB-MARK |
| 00003040850 | Lorazepam | 1 MG | 100 | ASH, Benzodiazepines | SQUIBB-MARK |
| 00003040860 | Lorazepam | 1 MG | 500 | ASH, Benzodiazepines | SQUIBB-MARK |
| 00003040875 | Lorazepam | 1 MG | 1000 | ASH, Benzodiazepines | SQUIBB-MARK |
| 00003048750 | Lorazepam | 2 MG | 100 | ASH, Benzodiazepines | SQUIBB-MARK |
| 00003048760 | Lorazepam | 2 MG | 500 | ASH, Benzodiazepines | SQUIBB-MARK |
| 00003048775 | Lorazepam | 2 MG | 1000 | ASH, Benzodiazepines | SQUIBB-MARK |
| 00003057450 | Oxazepam | 10 MG | 100 | ASH, Benzodiazepines | SQUIBB-MARK |

This table encompasses the different packaging and dosages of Benzodiazepines.

**Supplemental Table 4. Partial List of 1,267 National Drug Codes (NDCs)**

| National Drug Code | Generic Name | Strength | Package Size | Therapeutic Class | Manufacturer |
| --- | --- | --- | --- | --- | --- |
| 00008092581 | Zaleplon | 5 MG | 100 | Anxiolytic/Sedative/Hypnot NEC | MONARCH PHARMACEUTICALS |
| 00008092681 | Zaleplon | 10 MG | 100 | Anxiolytic/Sedative/Hypnot NEC | MONARCH PHARMACEUTICALS |
| 00024540110 | Zolpidem Tartrate | 5 MG | 30 | Anxiolytic/Sedative/Hypnot NEC | SANOFI-AVENTIS U.S. LLC |
| 00024540131 | Zolpidem Tartrate | 5 MG | 100 | Anxiolytic/Sedative/Hypnot NEC | SANOFI-AVENTIS U.S. LLC |
| 00024540134 | Zolpidem Tartrate | 5 MG | 100 | Anxiolytic/Sedative/Hypnot NEC | SANOFI-AVENTIS U.S. LLC |
| 00024540150 | Zolpidem Tartrate | 5 MG | 500 | Anxiolytic/Sedative/Hypnot NEC | SANOFI-AVENTIS U.S. LLC |
| 00024542110 | Zolpidem Tartrate | 10 MG | 30 | Anxiolytic/Sedative/Hypnot NEC | SANOFI-SYNTHELABO INC. |
| 00024542131 | Zolpidem Tartrate | 10 MG | 100 | Anxiolytic/Sedative/Hypnot NEC | SANOFI-AVENTIS U.S. LLC |
| 00024542134 | Zolpidem Tartrate | 10 MG | 100 | Anxiolytic/Sedative/Hypnot NEC | SANOFI-AVENTIS U.S. LLC |
| 00024542150 | Zolpidem Tartrate | 10 MG | 500 | Anxiolytic/Sedative/Hypnot NEC | SANOFI-AVENTIS U.S. LLC |
| 00024550110 | Zolpidem Tartrate | 6.25 MG | 30 | Anxiolytic/Sedative/Hypnot NEC | SANOFI-AVENTIS U.S. LLC |
| 00024550131 | Zolpidem Tartrate | 6.25 MG | 100 | Anxiolytic/Sedative/Hypnot | SANOFI-AVENTIS U.S. |

| | | | | | |
|---|---|---|---|---|---|
| | | | | NEC | LLC |
| 00024550134 | Zolpidem Tartrate | 6.25 MG | 100 | Anxiolytic/Sedative/Hypnot NEC | SANOFI-AVENTIS U.S. LLC |
| 00024550150 | Zolpidem Tartrate | 6.25 MG | 500 | Anxiolytic/Sedative/Hypnot NEC | SANOFI-AVENTIS U.S. LLC |
| 00024552110 | Zolpidem Tartrate | 12.5 MG | 30 | Anxiolytic/Sedative/Hypnot NEC | SANOFI-AVENTIS U.S. LLC |
| 00024552131 | Zolpidem Tartrate | 12.5 MG | 100 | Anxiolytic/Sedative/Hypnot NEC | SANOFI-AVENTIS U.S. LLC |
| 00024552134 | Zolpidem Tartrate | 12.5 MG | 100 | Anxiolytic/Sedative/Hypnot NEC | SANOFI-AVENTIS U.S. LLC |
| 00024552150 | Zolpidem Tartrate | 12.5 MG | 500 | Anxiolytic/Sedative/Hypnot NEC | SANOFI-AVENTIS U.S. LLC |
| 00025540131 | Zolpidem Tartrate | 5 MG | 100 | Anxiolytic/Sedative/Hypnot NEC | SANOFI-SYNTHELABO INC. |
| 00025540134 | Zolpidem Tartrate | 5 MG | 100 | Anxiolytic/Sedative/Hypnot NEC | SANOFI-SYNTHELABO INC. |
| 00025542130 | Zolpidem Tartrate | 10 MG | 30 | Anxiolytic/Sedative/Hypnot NEC | SEARLE, G.D., & CO. |
| 00025542131 | Zolpidem Tartrate | 10 MG | 100 | Anxiolytic/Sedative/Hypnot NEC | SANOFI-SYNTHELABO INC. |

This table encompasses the different packaging and dosages of Z-Drugs.

**Supplemental Table 5. Baseline Demographics and Clinical Characteristics of the Propensity Score-Matched “Cohort without DORA” *versus* “Cohort with DORA” for VCT to Determine the Impact of DORA on ADRD.** DORA, dual orexin receptor antagonist; Green Tables: all insomnia subjects (age 45-120) selected into the DORA-VCT. Blue Tables: male insomnia subjects (age 45-120) selected into the DORA-VCT. Pink Tables: female subjects (age 45-120) selected into the DORA-VCT. Treatment Group (Cohort with DORA) *versus* Control group (Cohort without DORA). Comorbidities were defined using PheCode groupings from the claim history prior to the index date. SMD, standardized mean difference; $< |0.1|$ can be considered a sign of balance.

| **All** | **Treatment Group** | **Control Group** | **SMD** |
| --- | --- | --- | --- |
| **Age Mean (SD)** | 58.09 (8.70) | 57.87 (8.63) | 0.03 |
| **Comorbidity** | **Treatment Group** | **Control Group** | **SMD** |
| Sleep Disorders | 10,983 (100.0%) | 10,983 (100.0%) | 0 |
| Obstructive Sleep Apnea | 4,187 (38.1%) | 3,652 (33.3%) | 0.102 |
| Cardiovascular Disorders | 9,954 (90.6%) | 9,802 (89.2%) | 0.046 |
| Gastrointestinal Disorders | 4,297 (39.1%) | 4,153 (37.8%) | 0.027 |
| Pulmonary Disorders | 4,933 (44.9%) | 4,824 (43.9%) | 0.02 |
| Renal Disorders | 1,161 (10.6%) | 1,027 (9.4%) | 0.041 |
| Endocrine Disorders | 4,116 (37.5%) | 3,699 (33.7%) | 0.079 |
| Hematological Disorders | 3,171 (28.9%) | 3,044 (27.7%) | 0.026 |
| Pain Conditions | 10,163 (92.5%) | 10,076 (91.7%) | 0.029 |
| Mental Health Issues | 8,474 (77.2%) | 8,382 (76.3%) | 0.02 |
| Substance Abuses | 1,037 (9.4%) | 1,017 (9.3%) | 0.006 |
| **Mean Propensity Score** | 0.02 | 0.02 | 0 |
| **Male** | **Treatment Group** | **Control Group** | **SMD** |
| **Age Mean (SD)** | 58.85 (9.01) | 58.68 (9.09) | 0.02 |
| **Comorbidity** | **Treatment Group** | **Control Group** | **SMD** |
| Sleep Disorders | 3,970 (100.0%) | 3,970 (100.0%) | 0 |

| | | | |
|---|---|---|---|
| Obstructive Sleep Apnea | 1,928 (48.6%) | 1,743 (43.9%) | 0.094 |
| Cardiovascular Disorders | 3,718 (93.7%) | 3,700 (93.2%) | 0.018 |
| Gastrointestinal Disorders | 1,362 (34.3%) | 1,344 (33.9%) | 0.01 |
| Pulmonary Disorders | 1,708 (43.0%) | 1,638 (41.3%) | 0.036 |
| Renal Disorders | 564 (14.2%) | 521 (13.1%) | 0.032 |
| Endocrine Disorders | 986 (24.8%) | 870 (21.9%) | 0.069 |
| Hematological Disorders | 978 (24.6%) | 968 (24.4%) | 0.006 |
| Pain Conditions | 3,576 (90.1%) | 3,585 (90.3%) | 0.008 |
| Mental Health Issues | 2,740 (69.0%) | 2,680 (67.5%) | 0.032 |
| Substance Abuses | 395 (9.9%) | 434 (10.9%) | 0.032 |
| **Mean Propensity Score** | 0.02 | 0.02 | 0 |
| **Female** | **Treatment Group** | **Control Group** | **SMD** |
| **Age Mean (SD)** | 57.67 (8.51) | 57.62 (8.57) | 0.01 |
| **Comorbidity** | **Treatment Group** | **Control Group** | **SMD** |
| Sleep Disorders | 7,015 (100.0%) | 7,015 (100.0%) | 0 |
| Obstructive Sleep Apnea | 2,259 (32.2%) | 1,985 (28.3%) | 0.085 |
| Cardiovascular Disorders | 6,239 (88.9%) | 6,036 (86.0%) | 0.088 |
| Gastrointestinal Disorders | 2,934 (41.8%) | 2,781 (39.6%) | 0.044 |
| Pulmonary Disorders | 3,228 (46.0%) | 3,173 (45.2%) | 0.016 |
| Renal Disorders | 596 (8.5%) | 548 (7.8%) | 0.025 |
| Endocrine Disorders | 3,126 (44.6%) | 2,837 (40.4%) | 0.083 |
| Hematological Disorders | 2,194 (31.3%) | 2,067 (29.5%) | 0.039 |
| Pain Conditions | 6,588 (93.9%) | 6,529 (93.1%) | 0.034 |
| Mental Health Issues | 5,735 (81.8%) | 5,555 (79.2%) | 0.065 |
| Substance Abuses | 645 (9.2%) | 532 (7.6%) | 0.058 |
| **Mean Propensity Score** | 0.02 | 0.02 | 0 |

**Supplemental Table 6. Baseline Demographics and Clinical Characteristics of the Propensity Score-Matched “Cohort without DORA” *versus* “Cohort with DORA” for VCT to Determine the Impact of DORA on MCI.** DORA, dual orexin receptor antagonist; Green Tables: all insomnia subjects (age 45-120) selected into the DORA-VCT. Blue Tables: male insomnia subjects (age 45-120) selected into the DORA-VCT. Pink Tables: female subjects (age 45-120) selected into the DORA-VCT. Treatment Group (Cohort with DORA) *versus* Control group (Cohort without DORA). Comorbidities were defined using PheCode groupings from the claim history prior to the index date. SMD, standardized mean difference; $< |0.1|$ can be considered a sign of balance.

| All | Treatment Group | Control Group | SMD |
| --- | --- | --- | --- |
| **Age Mean (SD)** | 58.32 (8.97) | 58.13 (9.00) | 0.02 |
| **Comorbidity** | **Treatment Group** | **Control Group** | **SMD** |
| Sleep Disorders | 11,143 (100.0%) | 11,143 (100.0%) | 0 |
| Obstructive Sleep Apnea | 4,226 (37.9%) | 3,785 (34.0%) | 0.083 |
| Cardiovascular Disorders | 10,109 (90.7%) | 9,964 (89.4%) | 0.044 |
| Gastrointestinal Disorders | 4,366 (39.2%) | 4,216 (37.8%) | 0.028 |
| Pulmonary Disorders | 5,048 (45.3%) | 4,937 (44.3%) | 0.02 |
| Renal Disorders | 1,225 (11.0%) | 1,114 (10.0%) | 0.033 |
| Endocrine Disorders | 4,204 (37.7%) | 3,904 (35.0%) | 0.056 |
| Hematological Disorders | 3,269 (29.3%) | 3,137 (28.2%) | 0.026 |
| Pain Conditions | 10,319 (92.6%) | 10,254 (92.0%) | 0.022 |
| Mental Health Issues | 8,618 (77.3%) | 8,415 (75.5%) | 0.043 |
| Substance Abuses | 1,054 (9.5%) | 1,020 (9.2%) | 0.011 |
| **Mean Propensity Score** | 0.02 | 0.02 | 0 |
| **Male** | **Treatment Group** | **Control Group** | **SMD** |
| **Age Mean (SD)** | 59.04 (9.22) | 58.85 (9.17) | 0.02 |
| **Comorbidity** | **Treatment Group** | **Control Group** | **SMD** |
| Sleep Disorders | 4,026 (100.0%) | 4,026 (100.0%) | 0 |

| | | | |
|---|---|---|---|
| Obstructive Sleep Apnea | 1,947 (48.4%) | 1,710 (42.5%) | 0.118 |
| Cardiovascular Disorders | 3,771 (93.7%) | 3,752 (93.2%) | 0.019 |
| Gastrointestinal Disorders | 1,380 (34.3%) | 1,329 (33.0%) | 0.027 |
| Pulmonary Disorders | 1,743 (43.3%) | 1,684 (41.8%) | 0.03 |
| Renal Disorders | 589 (14.6%) | 549 (13.6%) | 0.029 |
| Endocrine Disorders | 1,014 (25.2%) | 860 (21.4%) | 0.091 |
| Hematological Disorders | 1,020 (25.3%) | 984 (24.4%) | 0.021 |
| Pain Conditions | 3,631 (90.2%) | 3,630 (90.2%) | 0.001 |
| Mental Health Issues | 2,789 (69.3%) | 2,739 (68.0%) | 0.027 |
| Substance Abuses | 399 (9.9%) | 422 (10.5%) | 0.019 |
| **Mean Propensity Score** | 0.02 | 0.02 | 0 |
| **Female** | **Treatment Group** | **Control Group** | **SMD** |
| **Age Mean (SD)** | 57.93 (8.81) | 57.75 (8.88) | 0.02 |
| **Comorbidity** | **Treatment Group** | **Control Group** | **SMD** |
| Sleep Disorders | 7,120 (100.0%) | 7,120 (100.0%) | 0 |
| Obstructive Sleep Apnea | 2,282 (32.1%) | 1,975 (27.7%) | 0.094 |
| Cardiovascular Disorders | 6,342 (89.1%) | 6,126 (86.0%) | 0.092 |
| Gastrointestinal Disorders | 2,991 (42.0%) | 2,792 (39.2%) | 0.057 |
| Pulmonary Disorders | 3,307 (46.4%) | 3,235 (45.4%) | 0.02 |
| Renal Disorders | 637 (8.9%) | 583 (8.2%) | 0.027 |
| Endocrine Disorders | 3,190 (44.8%) | 2,878 (40.4%) | 0.089 |
| Hematological Disorders | 2,250 (31.6%) | 2,054 (28.8%) | 0.06 |
| Pain Conditions | 6,690 (94.0%) | 6,617 (92.9%) | 0.041 |
| Mental Health Issues | 5,830 (81.9%) | 5,708 (80.2%) | 0.044 |
| Substance Abuses | 658 (9.2%) | 553 (7.8%) | 0.053 |
| **Mean Propensity Score** | 0.02 | 0.02 | 0 |

**Supplemental Figure 1. Cohort Selection Flow Diagram.**

**a.** The study flow diagram shows how the Midlife Insomnia cohort was selected from the AllofUs database. Individuals with a first diagnosis of insomnia between ages 45 and 60 were selected to form the midlife insomnia cohort. Insomnia was defined using a comprehensive list of ICD-9 and ICD-10 codes corresponding to insomnia-related conditions in the electronic health record (EHR), with the earliest such diagnosis serving as the index date. Individuals with a documented diagnosis of insomnia before age 45 or after age 60 were excluded. The Control cohort was generated with 1:2 nearest-neighbor propensity score matching (PSM) of each insomnia case to two non-insomnia controls. Matching was constrained to individuals of the same sex, and controls had an index age within ±1 year and an index year within ±1 year of the corresponding case. Individuals without at least one suitable control were excluded from the matched samples. The impact of insomnia on the risks of ADRD or MCI was assessed with Kaplan-Meier (KM) plots and other analyses.

**b.** The study flow diagram shows how the Insomnia study cohort was selected from the IBM MarketScan databases. Individuals aged 45 to 120 years with at least one insomnia diagnosis were filtered for baseline comorbidity information, continuous health plan enrollment over 180 days, and use of insomnia medication. Those with DORA exposure and those diagnosed with ADRD or MCI prior to insomnia diagnosis were excluded. In the insomnia study cohort, DORA-treated subjects and non-DORA comparators were matched 1:1 using propensity score matching to generate a “Cohort without DORA” *versus* a “Cohort with DORA” for assessment of the impact of DORA on ADRD or MCI outcomes. Abbreviations: DORA, dual orexin receptor antagonist.

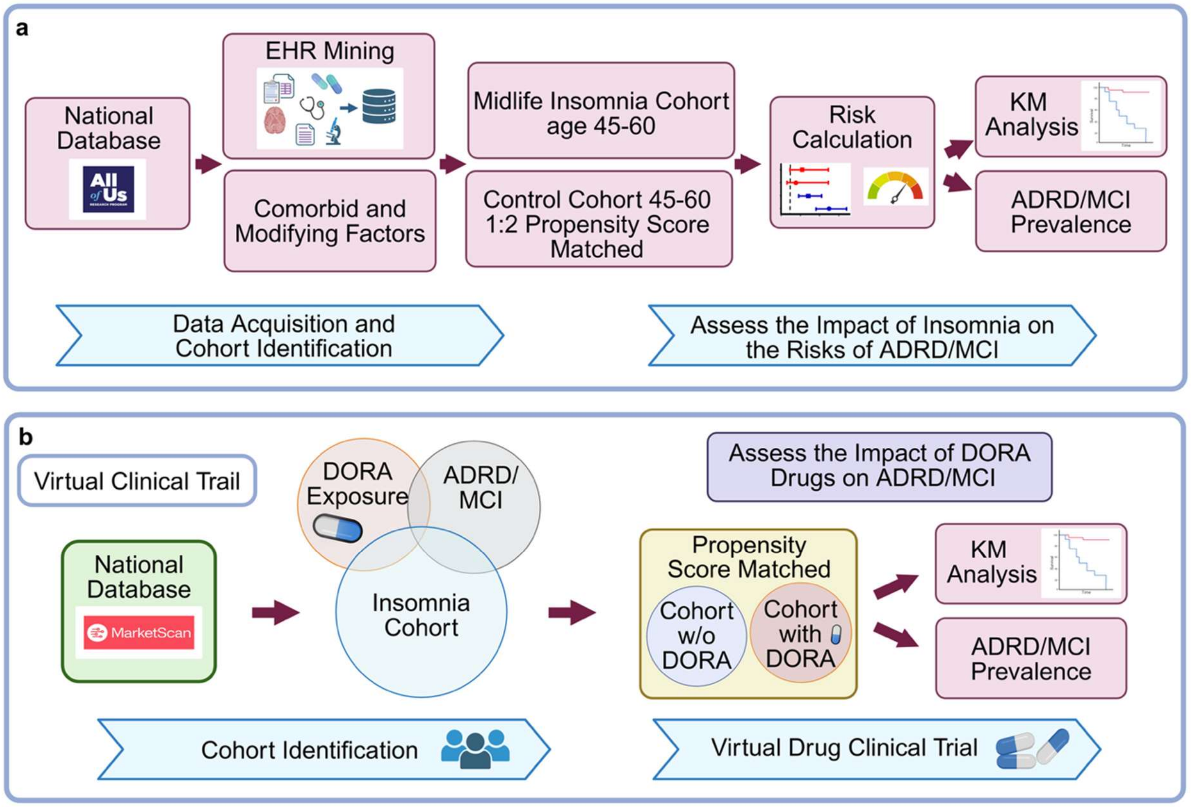

a
National Database
All of Us RESEARCH PROGRAM
EHR Mining
Comorbid and Modifying Factors
Midlife Insomnia Cohort age 45-60
Control Cohort 45-60 1:2 Propensity Score Matched
Risk Calculation
KM Analysis
ADRD/MCI Prevalence
Data Acquisition and Cohort Identification
Assess the Impact of Insomnia on the Risks of ADRD/MCI
b
Virtual Clinical Trail
National Database
MarketScan
DORA Exposure
ADRD/MCI
Insomnia Cohort
Assess the Impact of DORA Drugs on ADRD/MCI
Propensity Score Matched
Cohort w/o DORA
Cohort with DORA
KM Analysis
ADRD/MCI Prevalence
Cohort Identification
Virtual Drug Clinical Trial

#### Supplemental Figure 2. DORA Exposure Delays the Time of Onset of ADRD.

Kaplan-Meier curves show the median time from insomnia diagnosis to ADRD diagnosis (i.e., time to 50% onset) for participants aged 45-120 who were exposed to DORA versus those who were not. **a.** ADRD onset was significantly delayed in DORA-exposed participants (n=207; Light Purple line) compared with non-exposed participants (n=300; Dark Purple line), with a delay of 434.5 days ($P < \cdot 001$). **b.** ADRD onset was significantly delayed in DORA-exposed males (n=89; Light Blue line) compared with non-exposed males (n=110; Dark Blue line), with a delay of 410 days ($P = .0028$). **c.** ADRD onset was significantly delayed in DORA-exposed females (n=121; Light Pink line) compared with non-exposed females (n=182; Dark Pink line), with a delay of 294 days ($P = .0028$).

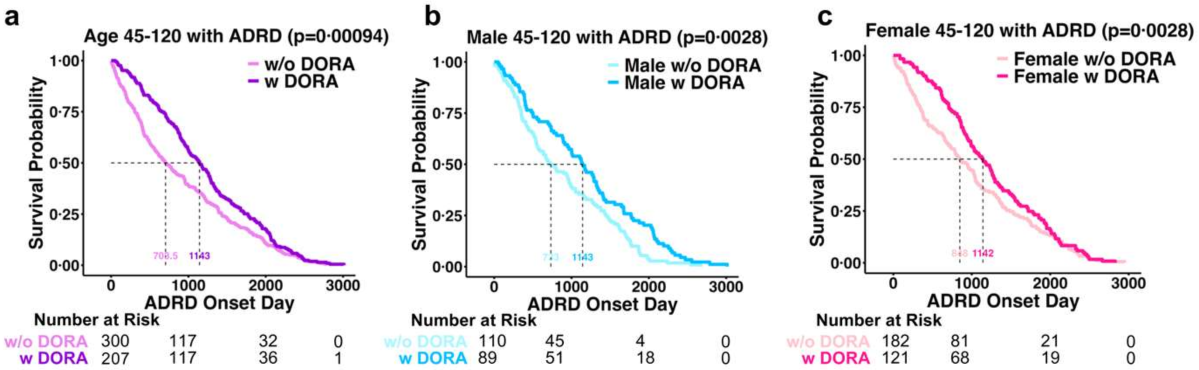

**Supplemental Figure 3. A Trend of Delays in the Time to Onset of MCI with DORA Exposure.**

Kaplan-Meier curves show the median time from insomnia diagnosis to MCI diagnosis (i.e., the time to 50% onset) for participants who were exposed to DORA *versus* those who were not exposed. **a.** A trend of delay in MCI onset was seen in DORA-exposed participants aged 45-120 (n=119; Light Purple line) compared with non-exposed participants (n=139; Dark Purple line), with a delay of 220 days ($P = .13$). **b.** DORA-exposed males (n=46; Light Blue line) showed a trend toward delayed MCI onset compared with non-exposed males (n=64; Dark Blue line), with a delay of 197.5 days ($P = .34$). **c.** A trend of delay in MCI onset was seen in DORA-exposed females (n=73; Light Pink line) compared with non-exposed females (n=87; Dark Pink line), with a delay of 370.5 days ($P = .34$). **d.** A trend of delay in MCI onset was seen in DORA-exposed participants aged 61-120 (n=49; Light Purple line) compared with non-exposed participants (n=78; Dark Purple line), with a delay of 275 days ($p=0·2$). **e.** DORA-exposed males (n=22; Light Blue line) showed a trend toward delayed MCI onset compared with non-exposed males (n=45; Dark Blue line), with a delay of 411.5 days ($P = .29$). **f.** A trend of delay in MCI onset was seen in DORA-exposed females (n=26; Light Pink line) compared with non-exposed females (n=47; Dark Pink line), with a delay of 418 days ($P = .29$).

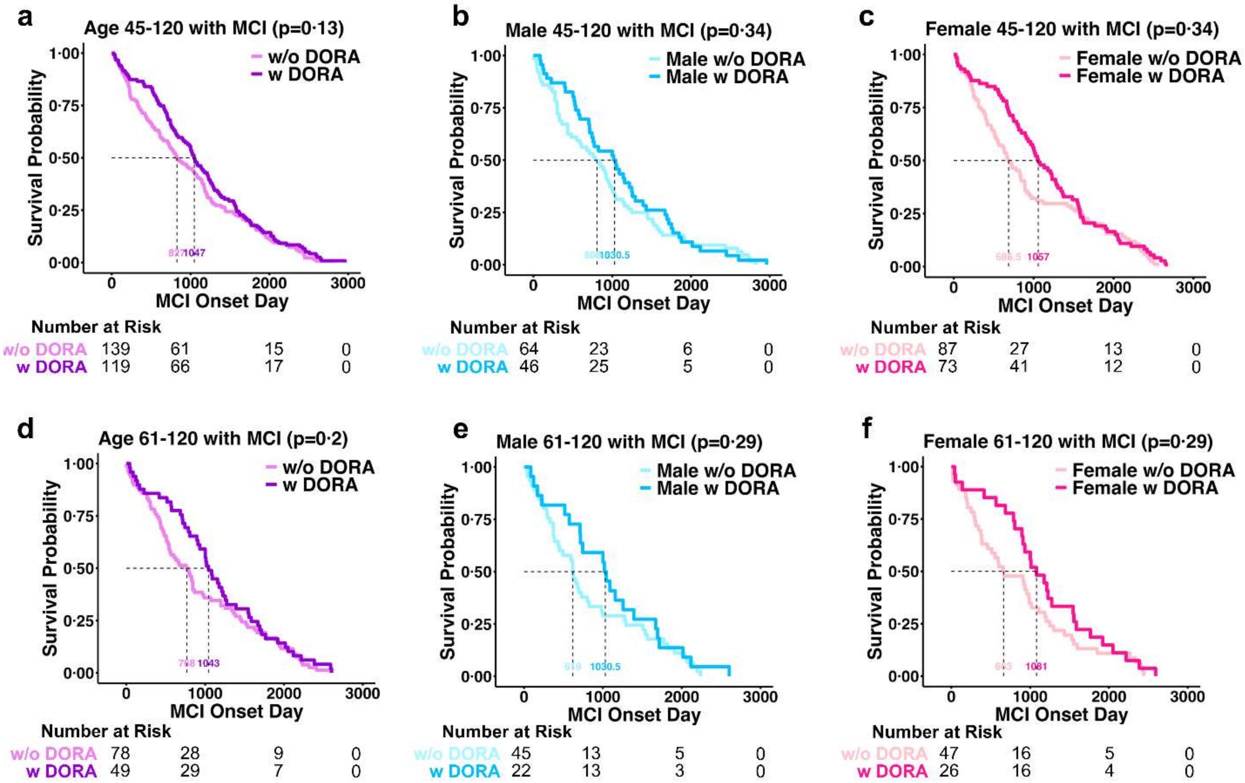

a
Age 45-120 with MCI (p=0·13)
w/o DORA
w DORA
Survival Probability
1·00
0·75
0·50
0·25
0·00
827
1047
0 1000 2000 3000
MCI Onset Day
Number at Risk
w/o DORA 139 61 15 0
w DORA 119 66 17 0

b
Male 45-120 with MCI (p=0·34)
Male w/o DORA
Male w DORA
Survival Probability
1·00
0·75
0·50
0·25
0·00
1030.5
0 1000 2000 3000
MCI Onset Day
Number at Risk
w/o DORA 64 23 6 0
w DORA 46 25 5 0

c
Female 45-120 with MCI (p=0·34)
Female w/o DORA
Female w DORA
Survival Probability
1·00
0·75
0·50
0·25
0·00
686.5
1057
0 1000 2000 3000
MCI Onset Day
Number at Risk
w/o DORA 87 27 13 0
w DORA 73 41 12 0

d
Age 61-120 with MCI (p=0·2)
w/o DORA
w DORA
Survival Probability
1·00
0·75
0·50
0·25
0·00
768
1043
0 1000 2000 3000
MCI Onset Day
Number at Risk
w/o DORA 78 28 9 0
w DORA 49 29 7 0

e
Male 61-120 with MCI (p=0·29)
Male w/o DORA
Male w DORA
Survival Probability
1·00
0·75
0·50
0·25
0·00
619
1030.5
0 1000 2000 3000
MCI Onset Day
Number at Risk
w/o DORA 45 13 5 0
w DORA 22 13 3 0

f
Female 61-120 with MCI (p=0·29)
Female w/o DORA
Female w DORA
Survival Probability
1·00
0·75
0·50
0·25
0·00
663
1081
0 1000 2000 3000
MCI Onset Day
Number at Risk
w/o DORA 47 16 5 0
w DORA 26 16 4 0

### eMethods 1. All of Us diagnostic code definitions

#### Insomnia

Insomnia was defined using a comprehensive list of International Classification of Diseases Ninth Revision (ICD-9) and Tenth Revision (ICD-10) codes corresponding to insomnia-related conditions (327.00, 327.01, 327.02, 780.51, 780.52, F51.01, F51.02, F51.03, F51.04, F51.05, F51.09, F51.8, F51.9, G47.00, G47.01, and G47.09), with the earliest such diagnosis serving as the index date.

#### ADRD and MCI

We defined ADRD using validated ICD-9 and ICD-10 codes: Alzheimer disease (331·0, G30·0, G30·1, G30·8, G30·9), vascular dementia (290·40, 290·41, F01·50, F01·51), Lewy body dementia (331·82, G31·83), frontotemporal dementia (331·19, G31·09), and primary progressive aphasia (331·11, G31·01). Similarly, an MCI diagnosis was confirmed using the code set: 331·83 and G31·84.

### eMethods 2. MarketScan diagnostic definitions and matching implementation

#### Insomnia

Using data from 2013 to 2021, including longitudinal, de-identified administrative health care claims for more than 100 million commercially insured individuals and Medicare beneficiaries in the United States (i.e., enrollment, inpatient, outpatient, and pharmacy records), we applied the workflow outlined (Figure 1b) to develop suitable study cohorts for the VCT. We compiled a list of ICD codes for the Target Conditions and identified 908,593 individuals aged 45 to 120 years with a confirmed diagnosis of insomnia (the Insomnia Cohort). Diagnoses were determined by ICD-9 codes (307.42, 780.50, 780.52, 780.54) and ICD-10 codes (G47.00, G47.9, Z73.819). The ICD code selection criteria were more stringent than those used in the study design using the AllofUs database, with a focus on organic insomnia

#### PheCode representation

The clinical domains were grouped into 9 high-level clinical domains (e.g., endocrine disorders, mental health issues, cardiovascular disorders, and pain conditions) to build a "PheCode vector" for high-dimensional propensity score matching with similar mean propensity scores (Supplemental Tables 5 and 6).
